# ‘It’s a domino effect’: Stakeholder Perspectives on the Impact of Increased Heat on Sleep and Mental Health in Scottish Care Homes

**DOI:** 10.64898/2026.12.17.26370548

**Authors:** Tess Davis, Dwight C. K. Tse, Gráinne McGill, Sonja Oliveira, Zaeem Muhammad Farooq, John Quigley, Kimia Witte, Christopher J. White, Megan Crawford

**Affiliations:** Department of Psychological Sciences and Health, Faculty of Humanities & Social Sciences, University of Strathclyde, UK; Department of Architecture, Faculty of Humanities & Social Sciences, University of Strathclyde, UK; Department of Management Science, Strathclyde Business School, University of Strathclyde, UK; Department of Biomedical Engineering, Faculty of Engineering, University of Strathclyde, UK; Department of Civil and Environmental Engineering, Faculty of Engineering, University of Strathclyde, UK; Department of Architecture, School of Natural and Built Environment, Queen’s University Belfast, UK

**Author notes:** Corresponding Author: Megan Crawford, Department of Psychological Sciences and Health, Faculty of Humanities & Social Sciences, University of Strathclyde, Glasgow, G1 1QE, United Kingdom.

**Keywords:** Care homes, Sleep, Mental Health, Extreme Heat, Overheating, Older Adults, Climate Change, Participatory Systems Mapping

## Abstract

**Background:** Older adults are one of the most vulnerable groups affected by climate change related temperature increases, which can negatively impact sleep quality and mental heath. Care home settings pose unique challenges for this issue. The aim of this study was to explore stakeholder perspectives on how increased indoor temperatures impact care home residents’ sleep and mental health.

**Methods:** Co-production workshops were conducted with family members of adults living in care homes, as well as staff and managers of care homes and both health and local authority professionals (N = 13). Participatory systems mapping methodology, i.e. the Centre for the Evaluation of Complexity Across the Nexus (CECAN PSM) approach, was used to identify and map relationships between the factors influencing sleep, mental health and heat in care home settings. Content analysis was conducted on the data generated during the workshops.

**Results:** Stakeholders co-produced a map comprising 33 individual factors relating to the three focal factors (sleep, mental health and heat) and identified connections between factors. Content analysis of the workshop findings identified three overarching themes: care home staff had to *balance* various care priorities, had limited *control* over some factors affecting residents’ sleep and wellbeing during heatwaves, and faced reduced *capacity* to act on those factors that were within their control.

**Conclusion:** Stakeholder accounts highlight the complexity of the care home setting and identify potentially modifiable factors for potential intervention targets. The findings also inform the methodology for a future observational study in care homes.

**Statement of Significance:** This participatory systems mapping study highlights how stakeholders understand the interconnected challenges of heat, sleep and mental health in care homes. Their accounts suggest that protecting residents’ sleep and wellbeing during hot weather requires balancing competing care needs, often with limited control over relevant factors and insufficient capacity to act. The findings highlight why approaches to protecting sleep must consider the wider care system, rather than individual factors alone, and provide a foundation for future observational research and intervention development.

## Introduction

“*In Scotland, we’ve always been more concerned with keeping people warm in wintertime than we have in keeping them cool in summertime*” (Tina, Care Home Staff, W4). Climate change-driven temperature increases pose significant risks to both physical^1,2^ and mental health^3–5^. The evidence supporting the risk of increased heat poses on mental health lags behind the evidence for physical health, yet it is mounting. Spikes in hospital admissions related to mental illnesses and suicides can be attributed to rising temperatures^6,7^. The exact mechanisms underpinning this relationship remain somewhat unclear, although recent evidence points to possible culprits that include substance misuse and psychotropic medication, neurotransmitter imbalance, sleep disruptions^8^. For the most part, studies that have tested sleep disruptions as a possible mechanism have looked at interruptions at the global level (i.e., heat leads to disrupted sleep) rather than investigating more specific pathways, such as heat disrupting REM sleep to protect thermoregulatory responses, with knock-on effects on impaired emotion regulation, memory and cognition^9^. Age-related impairments in thermoregulation may increase older adults’ vulnerability to heat, while limitations in mobility or cognition can restrict their ability to engage in heat-protective behaviours. Sleep disruption may be a more consequential pathway for heat-related mental health impairment in this group than in younger adults^10,11^. Heat stress can also exacerbate chronic conditions among older adults like cardiovascular and respiratory diseases^12^ and negatively affect mental health through mechanisms including low mood, cognitive decline, and inflammation^13,14^. Furthermore, sedentary lifestyles^15^ can lead to social isolation, perceived loneliness and disengagement from social networks, further heightening vulnerability. Together, these factors limit access to heat-protective behaviours among older adults and increase mortality risk during heatwaves^10,15^. Studies using both subjective^16^ and objective methods^17,18^ have found that older adults’ sleep was negatively impacted by increased temperatures.

These mechanisms are often intensified in care home settings, with additional environmental and health-related challenges. Over 30% of care home residents experience depressive symptoms^19–22^ and are prescribed psychotropic medications, such as antidepressants, which can in turn impair thermoregulation^23^. In addition, care home residents are more likely to live sedentary lifestyles, further exacerbating impaired thermoregulation. Lastly, care home residents who have significant cognitive impairments are less able to communicate thermal discomfort^24^, may not be in control of indoor temperatures^25^ or may have limited ability to communicate or detect thermal discomfort^26^. Residents with reduced mobility or other physical impairments may also have difficulty accessing windows or operating ventilation controls, limiting their ability to respond independently to thermal discomfort^27,28^.

Overheating in care homes has been documented^29^, with studies identifying elevated room temperatures as a major contributor to sleep disruption^26,30^. However, currently, there is a lack of high-quality research on the sleep environment related to temperatures sleep and mental health. While studies have demonstrated overheating in care homes ^30–32^, including in the UK ^26,33^, those that have linked elevated temperatures to sleep disruption have largely relied on subjective measures of sleep, and few have modelled both indoor and outdoor temperatures simultaneously. No such studies exist in Scotland, but are needed. Scotland has historically been considered a moderate climate, however temperatures in Scotland are forecast to mirror global rising temperatures (Adaptation Scotland, 2021), and many Scottish buildings are built to retain heat. While some progress has been made to mitigate overheating in these settings, research has largely focused on environmental factors and physical health outcomes, neglecting the complex interplay between heat, sleep, mental health, particularly within bedroom environments.

The current study addresses a critical global challenge: the intersection of climate change and population ageing. Care home residents remain underrepresented in climate-health research, despite being among the most vulnerable populations to both the impacts of extreme heat and sleep disruption. Addressing this gap requires tailored, multidisciplinary approaches to understand how rising temperatures affect sleep and mental health, and to inform evidence-based strategies that enhance climate resilience in care homes. In this study, we conducted a series of stakeholder workshops to gather perspectives on how increased heat impacts sleep disruption and mental health outcomes in Scottish care homes. Systems-informed approaches, including participatory systems mapping (PSM), are increasingly used to explore complex climate-health challenges by: 1) understanding contextual influences, 2) identifying interacting determinants and 3) determining potential points for intervention^34–36^. From this, we adopted a co-production approach to ensure that insights from those with lived experience and direct knowledge of managing increased heat within the care sector were represented. As such, the main aim of this study was to develop a broad, complex and accurate understanding of how heat, sleep and mental health factors interact in care home settings.

## Methods

### Study Design

To develop a complex account of the intersection between heat, sleep and mental health in care home settings, we adopted a participatory systems mapping (PSM) approach. This qualitative systems-thinking method engages a range of stakeholders with domain-specific expertise over several workshops to co-create a shared representation of a complex problem, which is depicted by explicit elements, connections and networks^35^. These stakeholders should represent agents in a causal system with diverse perspectives of a problem, but with a collective interest in solutions^34^. The process of PSM prioritises stakeholder knowledge and meaning-making to ensure relevance for intervention development^37,38^, whilst avoiding modelling a complete system based on objective ‘truths’. This approach therefore aligns with a constructivist perspective, with the systems map being shaped by the subjective understanding, interpretations and experiences of stakeholders, alongside the core research team^39^. Specifically, we followed the Centre for the Evaluation of Complexity Across the Nexus (CECAN) PSM approach in this study. The purpose of CECAN PSM is to identify components of a system at a given time that are important, controllable and susceptible to change^34^. Primarily, we chose CECAN PSM because it would be appropriate for this study, due to the flexibility it provides, as well as the clear step-by-step framework for constructing a detailed, rich and meaningful map without losing depth. Ethical approval for this study was granted by the Department of Psychological Sciences and Health, University of Strathclyde on the 13^th^ of May 2026, Ref: 167.12.05.2026,

### Participant Recruitment

Workshop participants were recruited from the care sector, government organisations, academia and civil society identified through previous connections supported by Enabling Research in Care Homes (<u>ENRICH</u>). The study advert was also distributed among the University of Strathclyde Centre for Lifelong Learning’s mailing list. Individuals were eligible for inclusion if they were 18 years or older, based in the UK, and identified with one of the following categories: 1) working (or previously worked) as a health professional (either part-time or full time), who has experience of interacting with or treating older adults living in care homes; 2) has (or previously had) a family member or close friend living in a care home; 3) working (or previously worked) as a local authority professional (either part-time or full-time), who has experience of working with services or policies that directly impact care homes. In total, 22 individuals with sufficient expertise were invited to take part. Workshop attendance was determined by participant availability, rather than having separate workshops for the three care home experience categories. The study sample size was determined by the limited time and resources available to the research team, whilst trying to capture sufficient breadth of perspectives and complete the mapping exercises in full and reflecting common sample sizes in participatory systems mapping research^40^.

### Measures

#### Demographics and Participant Information

Demographic information (i.e. age, gender) was gathered alongside information about their experiences within care homes, including their: 1) role within care home settings (i.e. professional or personal), 2) role status (i.e. current, previous), 3) role description, 4) role length, 5) role responsibilities and 6) levels of interaction with care home residents and care home staff.

### Procedure

Seven workshops were conducted (either online, hybrid or in-person) from the University of Strathclyde campus between 3^rd^ June 2026 – 20^th^ August 2026, each lasting two hours. During the workshops, participants were asked to generate factors relevant to heat, sleep and mental health in care homes, draw and review connections indicating perceived causal relationships between these factors (with strength [weak, medium and strong] and directionality [positive, negative, neutral/unknown] weightings), and rate each factor in terms of their controllability by care home staff and the likelihood of change in the near future. See Table 1 for an overview of the workshop activities and outputs. The hybrid format was adopted to support accessibility and participant recruitment. Participants were paid £50.00 (i.e. £25.00 per hour) in Love2Shop vouchers for their time, and those who attended in-person were provided with lunch and reimbursed for any travel expenses.

**Table 1.** Workshop schedule.

| Workshop | Researchers | Participant Details | Activities |
|---|---|---|---|
| Workshop 1<br>03.06.26<br>Online | MC, TD, DT | N = 2<br>Care Home Manager<br>Family Care Home Resident | Step 2*: Gathering knowledge<br>Step 4: Brainstorming factors |
| Workshop 2<br>17.06.26<br>In-person | MC, TD, DT | N = 2<br>Local Authority Professional<br>Local Authority Professional | Step 2: Gathering knowledge<br>Step 4: Brainstorming factors |
| Workshop 3<br>22.06.26<br>Online | MC, TD | N = 3<br>Care Home Manager<br>Care Home Manager<br>Family Care Home Resident | Step 4: Brainstorming factors<br>Step 8: Rating factors |
| Workshop 4<br>01.07.26<br>Online | MC, TD | N = 2<br>Care Home Staff<br>Local Authority Professional | Step 4: Brainstorming factors<br>Step 8: Rating factors |
| Workshop 5<br>16.07.26<br>In-person | MC, TD, DT | N = 2<br>Health Professional<br>Local Authority Professional | Step 6: Connecting factors<br>Step 7: Checking connections |
| Workshop 6<br>27.07.26<br>Online | MC, TD, DT | N = 1<br>Care Home Volunteer | Step 7: Checking connections<br>Step 8: Rating factors |
| Workshop 7<br>20.08.26<br>Online | MC, TD | N = 1<br>Care Home Staff | Step 6: Connecting factors<br>Step 7: Checking connections<br>Step 8: Rating factors |

\*Note: Activities align with the 11 steps to creating PSM in a workshop setting from the CECAN practical guide<sup>35</sup>. Step 1 (Pick a focal problem) and Step 3 (Pick a focal factor) were completed prior to Workshop 1 by the team. Step 5 (Consolidate factors) was completed between Workshops 4 and 5 by MC and TD. Step 9 (Map analysis), Step 10 (Verification) and Step 11 (Scenarios) were conducted after Workshop 7 by MC and TD. The “final” map was sent around to all participants and feedback integrated. To ensure that all factor ratings had at least 3 ratings, we conducted one final “offline” factor rating meeting with two of the stakeholders form W2.

## Data Analysis

### System Map Development

MC and TD met for a map refinement meeting on 3^rd^ July 2026 between Workshops 4 and 5 to consolidate factors and refine causal connections between the consolidated factors and the 3 main focal factors (i.e. Heat, Sleep, and Mental Health). System maps were designed on paper during the workshop and then later digitalised using Microsoft PowerPoint.

### Analysis of Workshop Discussions

To contextualise the final system map, workshop recordings were transcribed and analysed using content analysis to represent additional stakeholder perspectives on this topic. TD read the transcripts and coded the material relating to the management of heat, sleep and mental health in care homes. Overlapping codes were merged and related codes were grouped into three overarching themes as identified by TD (i.e. Balance, Control, Capacity). These themes were reviewed and discussed with MC. A full list of quotes and element coding categorisation can be found in the Supplementary Online Materials.

### Factor Ratings

For all factors relating to sleep, heat and mental health generated by the participants, at least 3 participants were asked to rate each factor in terms of controllability and vulnerability to change. For controllability, participants were asked : ‘how much control do you think care homes (i.e. staff) have over this factor?’, which was measured on a 4-point scale ranging from 0 (‘*no control at all*’) to 3 (‘*complete control*’). For vulnerability to change, participants were asked ‘how much is this factor likely to change in the near future?’, which was measured on a 4-point scale from 0 (‘*not at all likely to change*’) to 3 (‘*very likely to change*’). Participants were permitted to provide decimal ratings to reflect judgements that fell between the numbered scale points. The means and standard deviations for the factor ratings were calculated for controllability and vulnerability-to-change ratings for each of the factors in the map. Category-level mean and SD scores were calculated separately from the means of the individual-factor scores within each category (heat, sleep, mental health and general).

## Reflexivity Statement

The research team brought complementary disciplinary expertise to the study. TD and CW contributed climate-related expertise. MC and DT contributed expertise in the measurement of sleep and mental health, with DT’s additional expertise on older adults. JQ has expertise in network and systems mapping. SDO, GMG and ZF contributed architectural and built environment expertise, brining perspectives on how building design, ventilation and environmental adaptations may shape thermal experiences in care homes. KW brought the interdisciplinary approaches to understanding how living systems experience their environment and in participatory approaches to capturing thermal experience for residents who may struggle to articulate it verbally. TD had previously undertaken a systems mapping project, whereas it was the first experience of this approach for all other authors. These backgrounds and experiences provided relevant knowledge, but also shaped workshop prompts and data analysis that may have influenced the findings. Recognising these potential influences is important when interpreting the findings of the systems mapping activity.

## Results

### Participant Characteristics

A total of 22 participants were invited to take part. From those, 13 participants (*M_Age_* = 60.92; *SD_Age_* = 13.68; 77% Female) attended the stakeholder workshops (see Table 2 for further participant information). The main reason for non-attendance at workshops was last-minute changes in availability due to other professional and personal commitments. The average length of service among care home professionals was 17 years (*SD* = 12.12 years), and for those whose friends and/or family members were care home residents, the length of stay was 3.50 years (*SD* = 1.12) on average. Of those who were care home professionals, 6 participants were retired, and 5 participants were still working in their role.

**Table 2.**
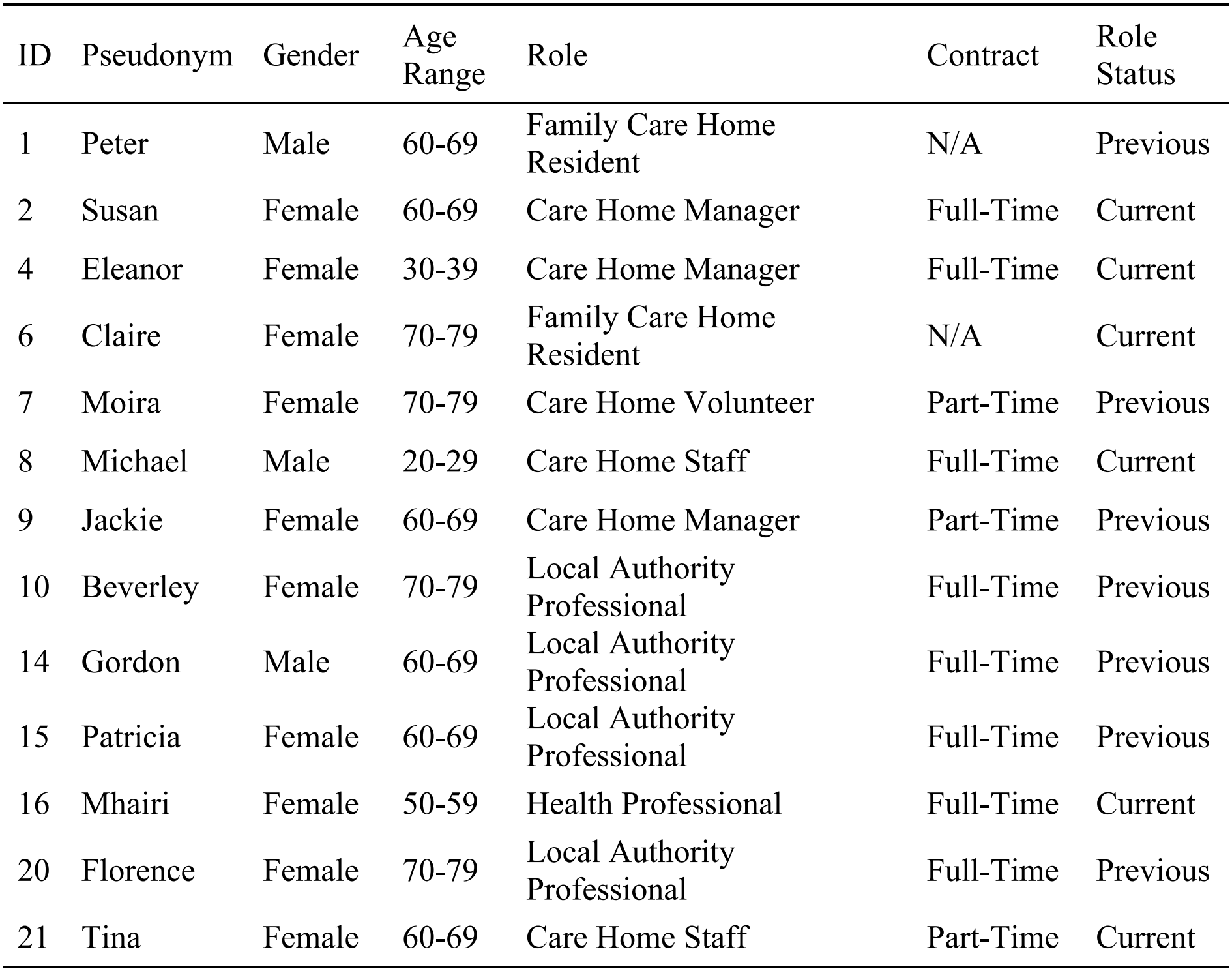
Participant Information.

### System Map

The final version of the system map included 33 factors (see supplemental table S1 for a description of each factor) and three main focal factors: Heat, Sleep and Mental Health. The factors were assigned to one of four categories: Heat (N = 8), Sleep (N = 6), Mental Health (N = 6) and General (N = 13). The full version of the systems map can be found in Figure 2, with separate maps for each factor category found in Supplement (Figure S1-4).

**Figure 1:**
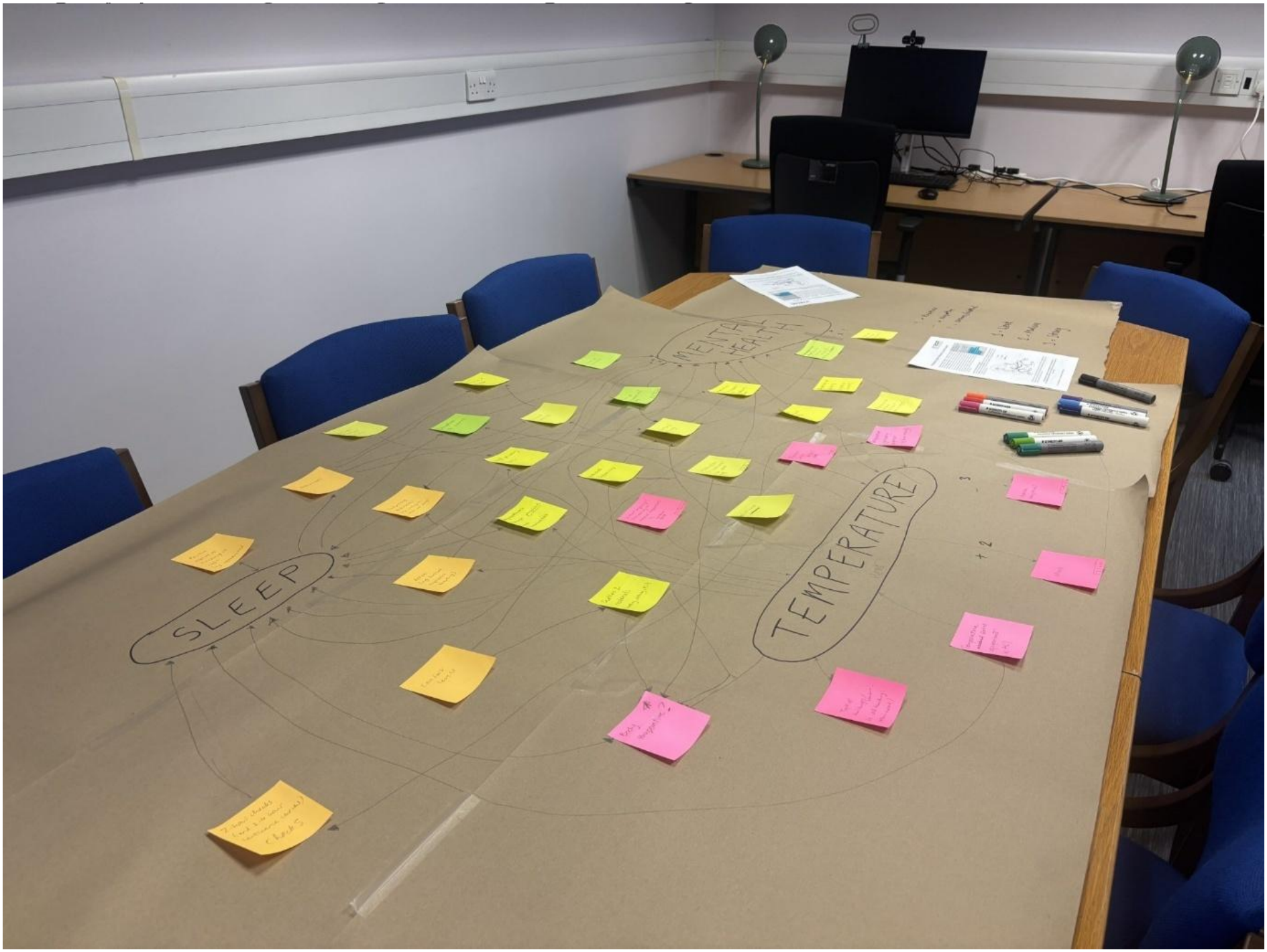
System map in development

**Figure 2.**
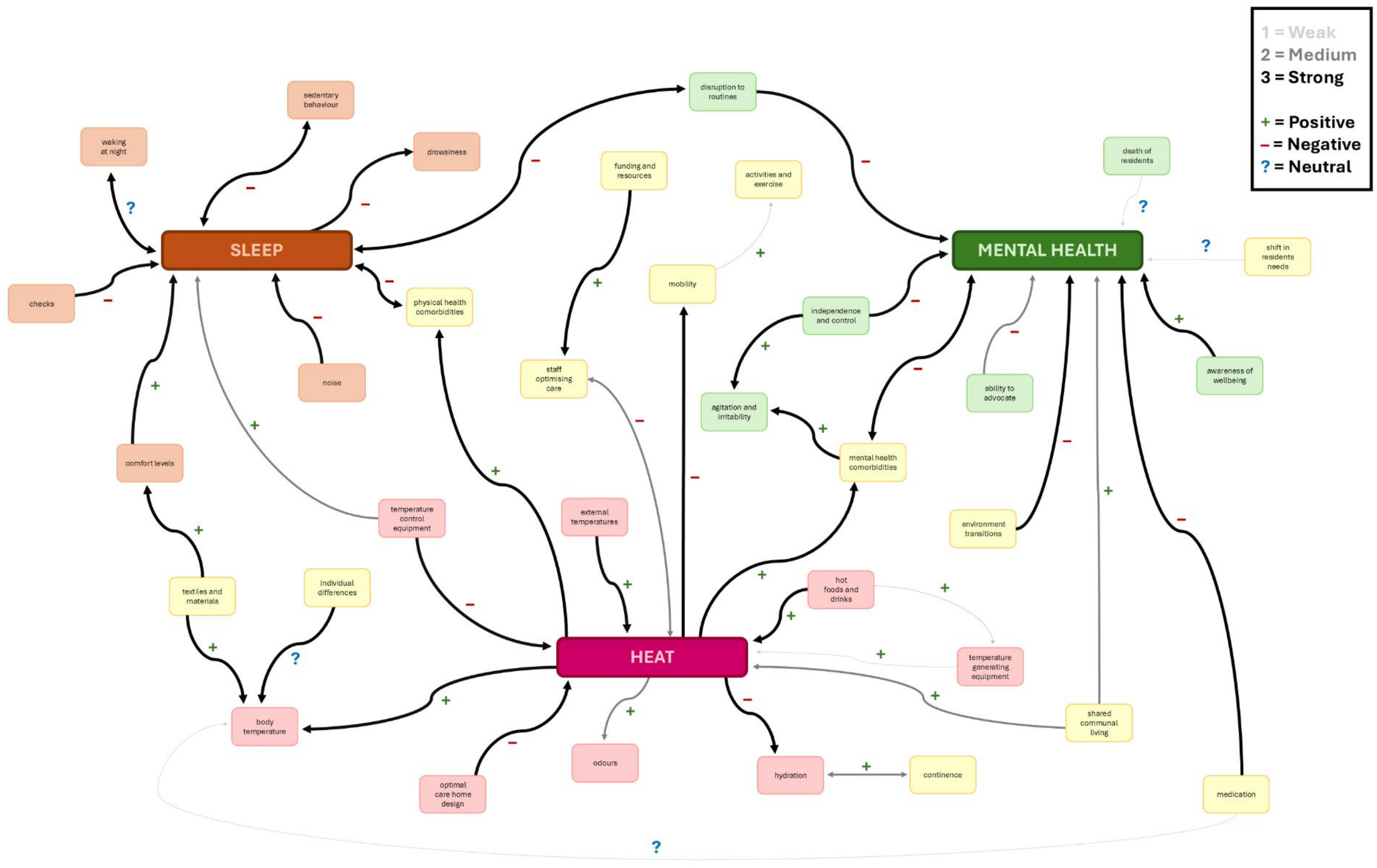
System map representing causal relationships between Heat, Sleep, Mental Health and General factors in Scottish Care Homes

### Cross-Factor Observations

Overall, stakeholders conveyed that considering the relationship between heat, sleep and mental health within Scottish care homes reflects a wider cultural issue of managing extreme heat within the UK, particularly older adults’ preparedness for extreme heat. For example, care homes are better equipped to manage the impact of cold weather than hot weather, which has historically been a greater threat to residents’ wellbeing. This had led to feelings of powerlessness within the sector of managing heat in care homes and increased calls for research to help inform care assessments about how to proactively manage temperature. In sum, stakeholders suggested that extreme heat overwhelms the limited capacity of care home staff to be able to balance and control residents’ sleep quality and mental wellbeing, in amongst a complex set of other interrelating factors, that puts residents’ health at risk.

#### Balance

Stakeholders argued that care home staff often have to balance multiple factors simultaneously that impact residents’ wellbeing, which result in trade-offs. This is typically in conjunction with *individual differences*, namely individualised care, reflecting the unique needs, preferences and behaviours of each resident. For example, one stakeholder expressed the difficulties in balancing individualisation with ensuring residents stay cool in hot weather, especially when their *awareness of wellbeing* or vulnerability to heat is impacted by reduced thermotolerance. When considering *waking at night*, *continence* and *checks* frequency, although some stakeholders suggest that individualised care is about “minimising that disruption during the night when and where you can” (Moira, Care Home Volunteer, W6), this can be difficult when trying to maintain safe hydration levels during extreme heat, especially among care home residents with increasingly complex needs: “trying to explain to somebody who’s suffering from dementia, the importance of drinking and drinking more when it’s warm can be difficult” (Tina, Care Home Staff, W4). The practicality of individualisation is often pronounced when navigating each residents’ temperature preferences. This can also present issues for a safe working environment for staff, as one stakeholder states: “[it’s] really difficult to try and come up with an environment that’s acceptable to everybody, not just the residents, but also the staff, because they’re working […] there’s a lot of quite physical activity going on - having to do that in a warm environment for 8 hours, it’s not great” (Peter, Family Care Home Resident, W1). On the other hand, it can be difficult for staff to judge the ‘right’ temperature for ageing residents, especially for those who have limited *ability to advocate*, as their “understanding of what’s hot or cold will be very, very different from that ageing individual” (Mhairi, Health Professional, W5).

Furthermore, stakeholders expressed that temperature regulation is regularly at odds with habits that determine residents *comfort levels*. Particularly when it comes to preferred *textiles and materials*, trying to maintain safe body temperatures can lead to emotional distress if a resident “finds comfort in having their fleecy blanket on their lap” (Eleanor, Care Home Manager, W1) or would never consider light clothing: “even when it was really hot, it would be a cardigan and slippers because that’s what she always had, and if you take that away from them, I don’t know if they feel vulnerable, but it’s not the thing that they’re used to, so yeah, that must affect them.” (Peter, Family Care Home Resident, W1). This is also the case for habitual eating and drinking behaviours with *hot foods and drinks*, which can not only increase *body temperature* (e.g. “she’s talking about drinking tea, whatever temperature that is, and she would still have soup and stew on a summer’s day”; Michael, Care Home Staff, W7), but also disturb the sleep cycle: “if your routine is to have a warm drink in the evening, it’s likely that your brain and body will associate that with your bedtime routine, [but] caffeine can be a stimulant as well” (Mhairi, Health Professional, W5). Therefore, with “all these conflicting messages” (Gordon, Local Authority Professional, W2), it becomes a question of which need to prioritise, and which need to sacrifice. For example, balancing *hydration* and *continence* is a daily issue for staff which is exacerbated in hot weather, whereby residents are encouraged to drink more, but the frequency of pad checks isn’t increased, leading to greater susceptibility of urinary tract infections. In addition, when considering *medication*, one stakeholder questioned whether medicating residents to sleep throughout the night was helpful, because with “a lot of medication and […] extra medication to help them sleep at night. So they’re sleeping at night, they’re sleeping during the day” leading to decreased *mobility* and increased *sedentary behaviour*, which would again in turn affect their thermoregulation (Gordon, Local Authority Professional, W2).

Looking forward, stakeholders debated how staff can manage balancing the interconnectivity of factors to their advantage, in order to improve wellbeing outcomes among care home residents. For example, one stakeholder mentioned that staff can help to make temperature management a social activity (e.g., “ice lollies”) with shaded outdoor *activities and exercise*, or summertime events involving family members, to encourage heat protective behaviours and improve mood (Patricia, Local Authority Professional, W2). In one workshop participants discussed the opportunity to put a positive spin on awakenings due to extreme heat by providing addition opportunity for 1-1, increase *mobility* and *hydration*. However, other stakeholders argued that *waking at night* is never a positive occurrence, and helping residents get back to sleep as soon as possible should be prioritised. Therefore, stakeholder highlighted that the opportunity for staff to balance factors successfully is determinant on their level of control over these factors, and their capacity to strategize. Key quotes relating to Balance considerations can be found in Table S2.

#### Control

Stakeholders conveyed that care home staff often have little control over factors that impact residents’ wellbeing during spells of extreme heat. This is due to increasing *external temperatures* adding complexity and novelty to the number of compounding factors staff have to manage daily to preserve sleep quality and mental wellbeing among residents. One stakeholder described how this vicious cycle can manifest in hot weather: “There were big problems when it came to summertime between staff and residents - if a resident is going to bed, they then become agitated, it then stops them from sleeping. You get increased falls and then they’re up all night. During the day, [they are] shattered, mobility is poor. If they’ve got visitors, they’re getting broken sleep. And then, I had some residents who were that exhausted, they would just be incontinent. So, their dignity and independence is [affected]” (Michael, Care Home Staff, W7). Not only is this in conjunction with residents’ experiencing reduced *independence and control* in extreme heat (“Not having the right pyjamas on, you end up too hot, not being able to change the covers easily because you have to ask somebody, so that will all impact somebody’s wellbeing because they’re losing that control”; Eleanor, Care Home Manager, W1), but also a refusal of heat-protective measures among some residents due to decreased *awareness of wellbeing* or overheating: “there’s so much resistance, […] they don’t particularly like things being changed. I think because they don’t actually feel too warm” (Florence, Local Authority Professional, W5). For stakeholders, this is characterised as a “domino effect” from an “interplay of different factors” (Beverley, Local Authority Professional, W4), which can manifest in poor mood across the care home via social contagion: “if one [resident] has a bad day, it can spread very, very quickly, especially if they’re shouting and requiring a lot of attention” (Michael, Care Home Staff, W7).

Furthermore, with extreme heat increasing in frequency, duration and unpredictability, stakeholders argued that staff have to prioritise short-term fixes over strategizing long-term solutions: “it’s an immediate thing to manage” (Gordon, Local Authority Professional, W2). Even some cases, *drowsiness* and *sedentary behaviour* among residents can be “easier for the care staff” to facilitate in hot weather, particularly after attempts to encourage social interaction have failed, so that “they can get on with other things”, even if this subsequently leads to boredom and distress from a lack of mental stimulation (Patricia, Local Authority Professional, W2). A lack of guidance or experience with problem-solving during extreme heat can also limit control among staff, however, some stakeholders suggested it’s a matter of staff exercising greater common sense and “knowing what suits [residents]” to deter reactive measures, such as *medication* (i.e. sedation), when other solutions may exist (Tina, Care Home Staff, W4). Moreover, in terms of *staff optimising care*, heightened stress levels can lead to negative heat-related discourse among staff that may impact residents’ perceptions of wellbeing: “if carers are going around, “oh god, it’s really, really warm today, isn’t it? It’s roasting”, somebody could be sitting there hearing “it’s warm, it’s warm, it’s warm” that’s reinforcing [the idea that] “I’m getting overly hot”, so perhaps carers use of language should may need to be looked at” (Gordon, Local Authority Professional, W2).

To combat this culmination of factors, stakeholders called for innovation and proactive measures to alleviate the pressure on care home staff and help facilitate greater control. This was evident when discussing *optimal care home design* (“architects have to take more note of how they’re designing buildings [to avoid] heat build-up”; Gordon, Local Authority Professional, W2) as well as *temperature control equipment* both in communal and private spaces (“I think all new builds should have air conditioning [which] can be individual to the resident”; Susan, Care Home Manager, W3”). Beyond structural changes to the care home environment, encouraging independence among residents to “do things themselves if they can, safely” (Michael, Care Home Staff, W7) during extreme heat events can also help to reduce the workload for staff, whilst improving morale in the care home setting. Strengthening communication between night and day staff during the handover period can also improve resident wellbeing across shift patterns. Nonetheless, stakeholders emphasised that these strategies to strengthen control over cascading factors within care homes is often dependent on capacity levels, which are often extremely limited, resulting in balancing negative health outcomes, rather than resolving them. Key quotes relating to the element of Control in care homes can be found in Supplementary Table S3.

#### Capacity

Stakeholders emphasised that care homes currently have very limited capacity to improve factors that impact residents’ sleep and wellbeing during extreme heat. This chiefly comes down to cost, with care homes in Scotland and the UK having minimal *funding and resources* to draw from. Stakeholders explained that care homes, and social care more widely, seldom receive targeted funding support for arising issues, like heatwaves, in comparison to other healthcare settings: “if they can’t get it right in hospitals, they’re never going to get it right in social care” (Eleanor, Care Home Manager, W1). As such, stakeholders argue that authorities are unwilling to fund the cost of *optimal care home design* or *temperature control equipment* to better manage increased heat in older care home buildings. Nonetheless, without appropriate funding, care home staff cannot simultaneously improve heat regulation, sleep quality or mental wellbeing among residents. In practice, this results in worsening temperature conditions being managed by care home staff with insufficient equipment: “It’s definitely warmer in care homes compared to when I started, and there’s less fans” (Eleanor, Care Home Manager, W1). The expense of any *temperature control equipment* within individual bedrooms is typically funded by residents’ family members (Eleanor, Care Home Manager, W1; Claire, Family Care Home Resident, W3), but this occurs on a case-by-case basis: “everyone assumes that every resident has got family […] it’s not [the private sector’s] responsibility to provide every resident with a fan” (Michael, Care Home Staff, W7).

Stakeholders also noted that persistent understaffing in care homes, driven largely by a lack of funding, leads to greater physical and cognitive demands on care home staff. This means that *staff optimising care* is seldom realistic during extreme heat events, particularly when heat impacts staff welfare and contributes further to staff shortages. As one stakeholder explained: “Sometimes [staff] are not working to their full capacity because they’re feeling overheated and lethargic, because they’re working in the same conditions that the residents are living in, that can then have a bit of a knock-on impact on the residents” (Tina, Care Home Staff, W4). This is further compounded by care home residents gradually over time having more significant and complex needs (i.e. *physical health comorbidities*, *mental health comorbidities*), which puts additional care strain on staff. Furthermore, stakeholders mentioned that the increasing use of temporary agency staff can impact communication about residents’ needs during critical periods, like extreme heat events, that can have a negative impact on residents’ health outcomes.

In addition to more funding, stakeholders argue there is an urgent need for updated training and other resources to help care home staff navigate the impact of extreme heat on residents sleep and wellbeing. This includes revised care plans where both heat tolerance and sleep quality are integrated within care assessments (i.e. “so that people’s preferences and responses to temperature were actually recognised, [communicated] and used proactively”; Beverley, Local Authority Professional, W4), as well as training for staff to recognise the symptoms of heat exhaustion and heat stroke. One participant also proposed assigning a ‘heat champion’ staff member who would be given protected time to help care homes evaluate their heat regulation strategies particularly in the bedroom and monitor impact on sleep and wellbeing: “you would have somebody in the care home whose responsibility was to look into heat build-up issues, to look into research, to note heat patterns, to raise staff awareness” (Gordon, Local Authority Professional, W2). Nonetheless, empowering care homes to think independently for themselves and develop strategies to combat extreme heat is reliant on staff members having the time and space to do so. Therefore, the level of capacity determines how much control staff have over heat, sleep and mental health factors, and their ability to balance these factors to maintain a high standard of wellbeing among care home residents. Key quotes relating to Capacity in care homes can be found in Table S4.

### Factor Ratings

The mean factor ratings for controllability and vulnerability to change can be found in Figure 3. *Shift in residents’ needs* (*M* = 0.00, *SD* = 0.00), *funding and resources* (*M* = 0.33, *SD* = 0.58) and *external temperatures* (*M* = 0.67, *SD* = 0.58) were rated as having the lowest controllability by care home staff, whereas *hydration* (*M* = 2.56, *SD* = 0.42), *checks* (*M* = 2.33, *SD* = 0.58) *sedentary behaviour* (*M* = 2.33, *SD* = 0.58), and *activities and exercise* (*M* = 2.33, *SD* = 0.58) were rated as having the highest controllability by care home staff. In terms of vulnerability to change, *mobility* (*M* = 0.67, *SD* = 0.58) and *environment transitions* (*M* = 0.77, *SD* = 0.51) were rated as least likely to change in the near future, whereas *staff optimising care* (*M* = 3.00, *SD* = 0.00) and *individual differences* (*M* = 3.00, *SD* = 0.00) were rated as most likely to change in the near future.

**Figure 3.**
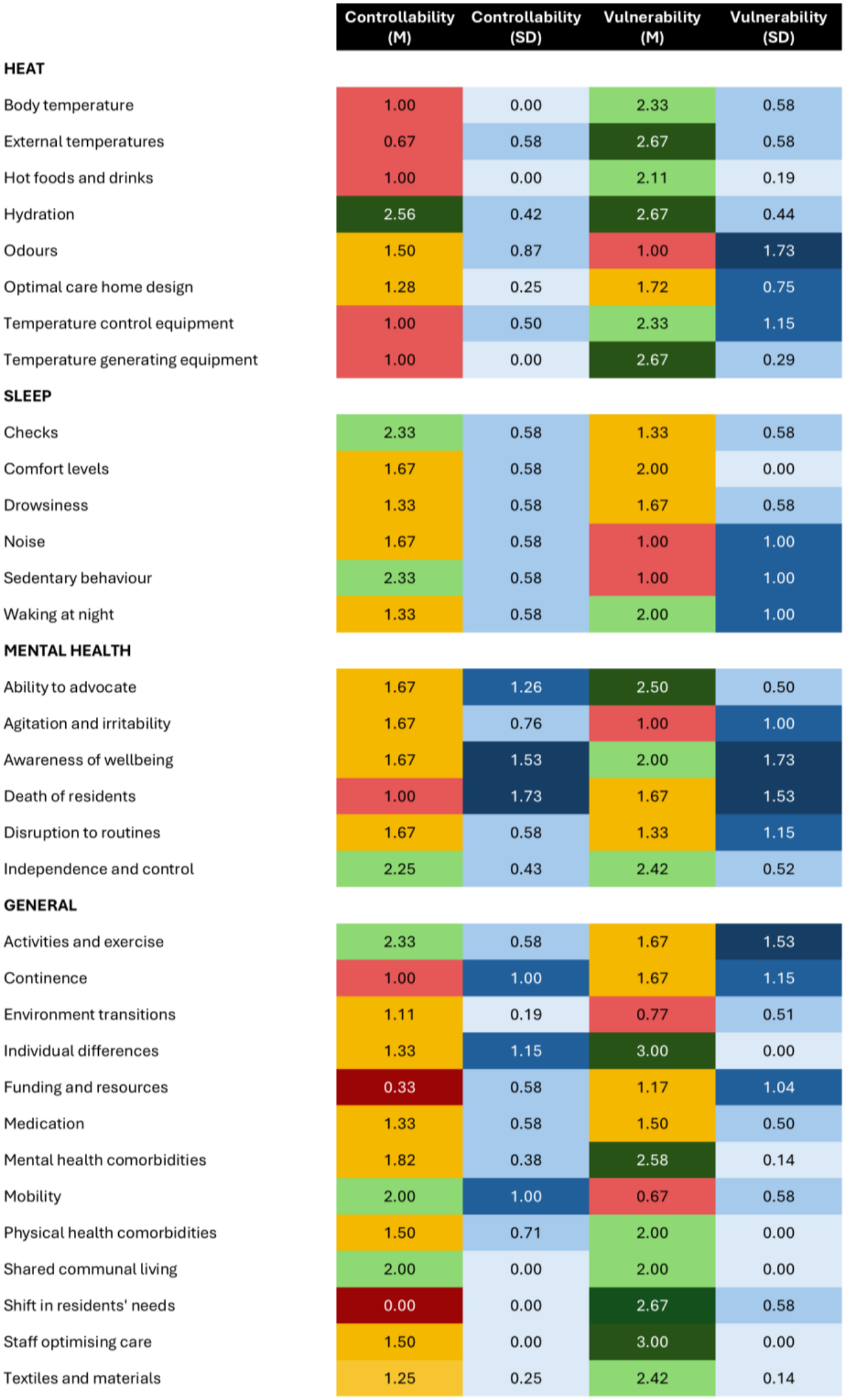
Factor Rating Means and Standard Deviations

Heat factors were rated as the least controllable by care home staff (*M* = 1.25, *SD* = 0.67), followed by General factors (*M* = 1.35, *SD* = 0.83) and Mental Health factors (*M* = 1.60, *SD* = 1.04), with Sleep factors (*M* = 1.78, *SD* = 0.65) considered to be the most controllable by care home staff. For vulnerability to change ratings, Sleep factors were rated as the least likely to change in the near future (*M* = 1.50, *SD* = 0.79), followed by General factors (*M* = 1.76, *SD* = 1.02), and Mental Health factors (*M* = 2.08, *SD* = 1.04), with Heat factors (*M* = 2.19, *SD* = 0.91) considered as the most likely to change in the near future.

### Factor Justifications

Across workshops, stakeholders expressed that it was harder to rate the controllability and vulnerability to change of some factors than others, due to varying levels of power by different types of staff, or top-down standards from regulatory bodies that must be complied with.

#### Balance

When rating the controllability and vulnerability to change of factors, stakeholders again spoke of multiple considerations that care home staff must balance to preserve residents’ basic physical needs in hot weather. For example, when discussing the provision of *hot foods and drinks* during extreme heat, one stakeholder expressed: “if the resident wants a hot tea, hot tea is better than no fluid at all” (Jackie, Care Home Manager, W3). However, managing residents’ heat regulation can be at the detriment of health-protective behaviours, such as (outdoor) exercise, or may impact social health, increasing isolation: “in care homes […] everybody’s in a great big communal sitting room, whereas there’s no reason why people can’t be spread out in small areas or even in their own room” (Jackie, Care Home Manager, W3). Furthermore, care home staff also have to balance factors that are determined in part by statutory regulations, such as for t*extiles and materials* (i.e. “water resistant covers over beds […], a lot of that is statutory”; Gordon, Local Authority Professional, W2), as well as residents’ individual preferences (i.e. “if people want to wear heavy clothing, you can try to persuade them, but you can’t insist […] - although you can be absolutely roasting, some people want to sleep in their dressing gowns”; Jackie, Care Home Manager, W3). Therefore, within care home settings, stakeholders argue that the controllability and susceptibility to change of one factor is determinant on a network of other factors and actors, which makes individual ratings challenging.

#### Control

In terms of control, during the factor rating activity, stakeholders reiterated that extreme heat intensifies prevailing influences on residents’ wellbeing. This includes control over resolving issues, particularly those related to *comfort levels* (e.g. “not all discomforts are always fixable at that particular time, [and] heat can make comfort harder to maintain”; Mhairi, Health Professional, W5), as well as unforeseen issues, that can impact factors such as *hydration* or *drowsiness* (e.g. “staff can adjust routines to support resident’s coping with heat, however disruptions can also happen unexpectedly“; Mhairi, Health Professional, W5). Care home staff’s level of control in hot weather is also dependent on processes at a higher level of management, such as procurement schedules for *hot foods and drinks* (e.g. “they’re doing their ordering maybe on a Thursday or Friday for the following week, and you don’t always know what the weather is going to be like“; Tina, Care Home Staff, W4), or the facilities available that reflect *optimal care home design* (e.g. “irrespective of what staff do, it’s highly unlikely that, with the way the building is [in terms of] the fixtures and fittings that are in place, that they can actually do very much“; Beverley, Local Authority Professional, W4). Although certain factors are easier to monitor than others, like *hydration*, stakeholders argued that “residents need to comply” (Tina, Care Home Staff, W4) to help staff overcome issues that arise in hot weather spells. Nonetheless, stakeholders emphasised that staff need to take account of their own behaviours, such as their “mindfulness about noise [which] can support better sleep” (Mhairi, Health Professional, W5), as well as how they talk about extreme heat: “[if] they are given a bit of training, they certainly have control over how they communicate with people and what they say” (Jackie, Care Home Manager, W3). Therefore, stakeholders argue that the controllability and vulnerability to change ratings are in part determined by the level of support available for support care home staff to manage the unpredictability and amplification of factors in extreme heat.

#### Capacity

Many stakeholder discussions during the factor rating activity echoed previous arguments from the main mapping activities related to the need for care home staff to be more vigilant in monitoring and managing extreme heat for residents, whilst already operating beyond reasonable capacity within their roles. For example, stakeholders expressed that staff “need to be proactive and observant” (Mhairi, Health Professional, W5), especially when looking for “non-verbal signs” (Tina, Care Home Staff, W4) among those with less a*bility to advocate* during hot weather. Nonetheless, stakeholders shared that staff require guidance, tools and other support (e.g. training) to action *staff optimising care*: “if staff have the tools that they need, then they can make a difference, but it’s whether or not they’ll have all of that available to them” (Moira, Care Home Volunteer, W6). In general, even without the pressures imposed by climate change, stakeholders highlighted that care homes are almost always understaffed, and *funding and resources* is “often a constant challenge” (Mhairi, Health Professional, W5). Nonetheless, some stakeholders were optimistic about the vulnerability to change of certain factors in the near future, in line with regulatory changes to the social care sector: “that’s going to happen in England, that they’re going to be looking at the whole social care provision, how it’s funded, and that will have an impact in Scotland […] - I would be hopeful and say it could change in the next five years or so” (Moira, Care Home Volunteer, W6). This could then provide needed support to care home staff in how to manage temperature-related issues, by providing “overarching statutory requirement[s] that changing temperatures should be considered” (Gordon, Local Authority Professional, Offline Factor Rating Activity). Therefore, stakeholders suggest that controllability and vulnerability to change ratings are based upon the current capacity levels of care home staff, which limit the attention that staff can give to emerging and prevailing factors on residents’ wellbeing in extreme heat contexts.

## Discussion

The aim of this study was to use participatory systems mapping to understand the complexities of managing the impact of increasing temperatures on sleep quality and mental health outcomes in Scottish care homes. Overall, findings suggest that care home settings are complex social care systems, with multiple parties affected by external temperature increases, including residents, their families and staff. Typically, Scottish care homes have been focused more on keeping residents warm in winter, but with a global increase in external temperatures, even Scottish care homes must now navigate the negative impacts of extreme heat. In this study, stakeholders identified interconnected factors through which increased indoor temperatures negatively impact sleep and subsequent mental health and wellbeing. The systems map also highlighted the vicious cycle of these relationships, with both sleep and mental health factors leading to certain behaviours or physiological responses that further affected thermoregulation or thermal comfort. The findings highlighted that staff must balance multiple factors simultaneously, often with limited capacity, and faced with factors beyond their control.

In terms of balance, stakeholders described competing care priorities, meaning there were typically trade-offs between residents’ physiological thermal comfort and/or perceptions of thermal comfort and actual external temperatures. Certain decisions had to be made with the individuals’ comfort and safety in mind, guided by preferences for meals, bedding, and clothing that conflicted with efforts to protect sleep. Disrupted sleep would then have a knock-on effect on mental health outcomes. A solution that was suggested to improve sleep and mental health in care homes under increasing temperatures was to focus on individualised approaches, which is further compounded by an ever-reducing capacity and lack of control (e.g., inability to control indoor temperatures in individual rooms in care home settings). The complexity of care homes has been well documented^41,42^, however only few studies have captured sleep and how the nocturnal care context is associated with different challenges compared to the daytime; each study highlighted the complex context and need for individualised approaches to improve the sleep of the residents^43–45^. To our knowledge, no studies have attempted to understand the impact of heat on both sleep and mental health within the complex context of a care home.

The complexity of the care homes and requirement for balancing multiple factors is complicated by limited control over some of the factors identified in the map. Stakeholders referred to several techniques applied to reduce heat and improve sleep and wellbeing that are within their control (e.g., ice lollies in the summer as a cooling and nostalgic ‘treat’). Such approaches may offer feasible options within existing constraints, complementing the measures outlined in the checklist from the Greater London Authority commissioned report^46^. Lack of control also related to striking the balance between giving residents autonomy to make decisions (e.g., heavy blankets for sleeping; choosing a hot drink before bed), but also making decisions that are in their best interest in terms of safety and potential to improve sleep quality (i.e., keeping them cool at night); a dichotomy that has been reported in previous literature^26^. Control to manage the impact of heat on sleep and mental health also were shaped by procurement decisions, building design and regulatory requirements, meaning that improvements in heat management must also be driven by changes at the organisation and statutory level^33^.

Even when staff have control over specific factors, they may lack the capacity to modify them. With increasing demands on care homes, in terms of: 1) an ageing UK population^47^, 2) more complex needs of residents entering care homes^48^, 3) funding that doesn’t match resident’s complex needs^49^, and 4) increasing external temperatures due to climate change^50^, there is a need for transformative, innovative and proactive solutions. Overheated working environments may further constrain staff capacity. Previous research has also highlighted care home staff reporting much higher temperatures than residents^26^. Increasing capacity requires more than just assigning additional responsibilities to the existing staff. Dedicated roles, such as heat champions, would offer innovative solutions, however, would require protected time, relevant training and practical support to improve residents sleep, mental health and wellbeing during heatwaves.

There are also several policy levers to target. One target in the UK is the Care Inspectorate; findings from our project could highlight the importance of measuring temperature indoors at night and invest in adaptation strategies to mitigate the impact on sleep and mental health. The inclusion of temperature resilience as a criterion for standard care and ensuring that care homes include temperature sensors in every residents’ bedroom and/or engage in retrofitting (i.e., improving ventilation) is critical. Inclusion of such standards in the Care Inspectorate (or another respective oversight body) would incentivise care homes to employ heat mitigation strategies to improve the sleep, mental health and wellbeing of their residents.

The findings have implications for future research studies aiming to understand the impact of increased heat on sleep and mental health of residents living in care homes, or for the impact of climate change on healthcare more generally. The systems map provides an initial overview of relevant variables to capture in future observational studies. Furthermore, the complexity of the care home context and the already reduced capacity highlights the need for non-invasive measurement devices to capture temperature, sleep and mental health data. In terms of informing future intervention attempts, it is important to highlight that sleep-related factors received the highest average perceived controllability ratings among the four categories, suggesting potential opportunities for future sleep quality interventions. A number of small-scale attempts to improve sleep have shown some promising results with interventions implemented as part of clustered randomised control trials^51,52^, and qualitative accounts of non-pharmacological strategies implemented by care home staff^53^.

The results need to be interpreted whilst considering the strengths and limitations of the study. A strength of the participatory design was that stakeholders with direct professional and personal experience of care homes generated the study findings with guidance from the researchers. There was limited opportunity however to include the voice of the residents, which was captured only indirectly through stakeholder anecdotes. Nonetheless, this is a future direction that the research team hope to gather on-site in several prospective co-design studies. Lastly, our sample was from Scottish care homes only, meaning these results are not fully applicable to other care homes in UK settings or beyond, with varying average external temperatures and different health providers (e.g. NHS England).

Although not a limitation, one important note to highlight is that the map is not and should not be considered a finalised map with all possible connections of all factors relevant to the impact of increased heat on mental health and sleep^35^. Consequently, some of the connections between individual factors may not have been drawn. For example, there is a path from sleep to mental health via *disruption to routines*, but there could be other relevant connections, such as via *agitation and irritability*. It is important to note that these additional connections were not suggested by the stakeholders, which does not mean they are absent. Importantly, the aim of this exercise is not to create a “‘true’ map,[…] but rather a map which is fit for our purpose, and which captures the various stakeholders’ views.”^35(page 64)^. These additional connections may not have been included because either connections were not obvious to the stakeholders, or they did not think they were worth mentioning (i.e. they did not consider them strong or novel enough) or resource constraints may have limited how fully relationships could be explored. Importantly, regardless of reason, an absent link does not necessarily mean an absent relationship, and this is for future research to explore in more detail. Instead, the map gives a useful starting point to help understand how stakeholders view this complex system and helps us capture the potential factors worth exploring further.

In summary, participatory systems mapping captured stakeholder perspectives on the interconnected influences of heat, sleep and mental health in Scottish care homes. Stakeholder accounts suggest that protecting residents sleep and mental health during heatwaves involves balancing competing care priorities, often with limited control over factors and with insufficient capacity to act. These findings point to the need for approaches that combine individualised care with system-wide change in the social care sector. The map provides a starting point for future observational research and the development of interventions to support residents’ sleep and mental wellbeing as temperatures rise.

## Acknowledgements

We would like to thank all participants who contributed to this study. Previous connections with care home staff and managers were supported through ENRICH (Enabling Research In Care Homes). We would also like to thank Dr Jenni Burton and Dr Karen Hedge for early discussions about research in care homes and policy implications. During preparation of this manuscript, some authors used Microsoft Copilot and EcoGPT [MC accessed in Nov 2026] to obtain feedback and suggested revisions to improve clarity of the arguments presented in selected discussion paragraphs. Assistance also included suggestions on organisation, and wording, and clarity when distinguishing stakeholder perspectives from empirically established effects. AI tools were **<u>not</u>** used to design the study, analyse the research data, derive the study themes or generate new arguments. Use was kept to a minimum, acknowledging the impact of AI on the environment and environmental justice^54^. MC reviewed and revised the resulting text and take full responsibility for the manuscript’s content and accuracy.

## Data Availability

The data from this study is available here [provide link to dataset saved on the Strathclyde server], investigators wishing to access this should contact the corresponding author (MC).

## Conflicts of Interest

Financial disclosure - Megan Crawford is a consultant for Signifier Medical Technologies.

This role is not relevant to the work presented here.

Non-financial disclosure – NA

All other authors have no conflicts of interest to disclose.

## CREDiT Statement

1. Conceptualization: MC, DT, GMG, SDO, ZF, JQ, KW, CW, TD
2. Methodology: MC, DT, TD
3. Formal analysis: TD, MC
4. Investigation: TD, MC, DT
5. Data Curation: TD
6. Writing - Original Draft: TD, MC
7. Writing - Review & Editing: MC, DT, GMG, SDO, ZF, JQ, KW, CW, TD
8. Visualization: TD
9. Supervision: MC, DT
10. Project administration: MC
11. Funding acquisition: MC, DT

