## Supplemental Files for "‘It’s a domino effect’: Stakeholder Perspectives on the Impact of Increased Heat on Sleep and Mental Health in Scottish Care Homes"

### Table S1: Factor Descriptions

| Factor | Category | Description |
| --- | --- | --- |
| Waking at night | Sleep | Positive (e.g. potential for hydration, mobility) and negative (e.g. sleep deprivation) aspects of being active at night |
| Checks | Sleep | Regular checks throughout the day and night for continence and patient safety |
| Comfort levels | Sleep | Residents’ levels of comfort throughout the day and night |
| Drowsiness | Sleep | Lack of alertness due to sleep deprivation |
| Noise | Sleep | Anything that would wake or keep the resident awake including buzzers/alarms or other residents shouting |
| Sedentary behaviour | Sleep | Residents will be more sedentary, sitting in chair all day for comfort, may nap and as a consequence residents are not ready to sleep at night |
| Death of residents | Mental Health | Impacts on the care home community following death of a resident |
| Disruption to routines | Mental Health | Flexibility of routines and consequences of disruption |
| Ability to advocate | Mental Health | Ability to voice issues, concerns or problems experienced |
| Independence and control | Mental Health | Residents’ perceptions of levels of independence and control over their environment, routines and behaviours within care home settings |
| Agitation and irritability | Mental Health | Expressed frustration, agitation and irritability among residents |
| Body temperature | Heat | Body temperature of residents and/or staff |
| External temperatures | Heat | Increased variability and frequency of extreme temperatures |
| Hot food and drinks | Heat | Residents often opted for heavier meals (e.g. soup), hot drinks (e.g. tea), and there was an increased provision of hot food/drinks from a procurement perspective |
| Hydration | Heat | How much liquid residents consume, including: physical and psychological effects of dehydration, tracking how much residents are drinking |
| Odours | Heat | Odours are more pronounced due to high temperatures and humidity |
| Optimal care home design | Heat | Typically, older buildings that retain heat, including considerations about: ventilation, windows (e.g. whether in direct sunlight), type of curtains (open/closed), other structural features |
| Temperature control equipment | Heat | Differences between individual air conditioning vs condensing units, as well as passive (e.g. built in features) vs active heat controls (e.g. individual thermostats in residents’ rooms) |

| | | |
|---|---|---|
| Temperature generating equipment | Heat | Electrical equipment that generates heat, including: hot food trolleys, profiling beds, air mattresses |
| Activities and exercise | General | Residents engaging in sports, gym classes, hobbies, reading, watching TV etc. |
| Environment transitions | General | Adjustment to care home environment during and after move-in stage, including: sleeping patterns vs care home bedtime schedules, changes to bed type (i.e. double to single), anxiety, worry and mental health challenges related to changing living circumstances |
| Awareness of wellbeing | General | Resident’s level of awareness of their own physical and mental wellbeing, including their ability to detect: overheating, dehydration, mood changes, poor sleep quality |
| Continence | General | Residents’ level of continence |
| Individual differences | General | Individual sensitivity and vulnerability to temperatures, variability in sleep quality, susceptibility to poor mental wellbeing |
| Funding and resources | General | Typical funding and resources that care homes receive |
| Medication | General | What medication residents are currently taking, including: sedatives, melatonin medication, interactions between (and the side effects of) multiple types of medication, and the side effects of medication (constipation, increased urinary frequency etc.) |
| Mental health comorbidities | General | Previous and current mental health complications, including dementia |
| Mobility | General | Mobility levels of residents |
| Physical health comorbidities | General | Previous and current physical health complications, including diabetes, skin conditions (e.g. rashes, infections), respiratory conditions (e.g. coughing/congestion, driven by humidity) |
| Shared communal living | General | Time spent in shared communal spaces (i.e. how many residents are in the room, and how this impacts temperatures) |
| Shift in residents' needs | General | Long-term shifts in the types of resident entering care home settings and their care requirements |
| Staff optimising care | General | Any activity that optimises care, e.g., staff champion roles (e.g. heat champions/move-in champions), staff mood, staff productivity, staff language, staff turnover (i.e. new staff), essential/ongoing staff training, care assessments, awareness |
| Textiles and materials | General | Water-resistant and fire-resistant bedding materials, heavy (polyester) clothing (especially pyjamas), bedding, blankets |

### Focused systems maps for each factor type

**Figure S1**

*System map representing causal relationships of Heat factors in Scottish Care Homes*

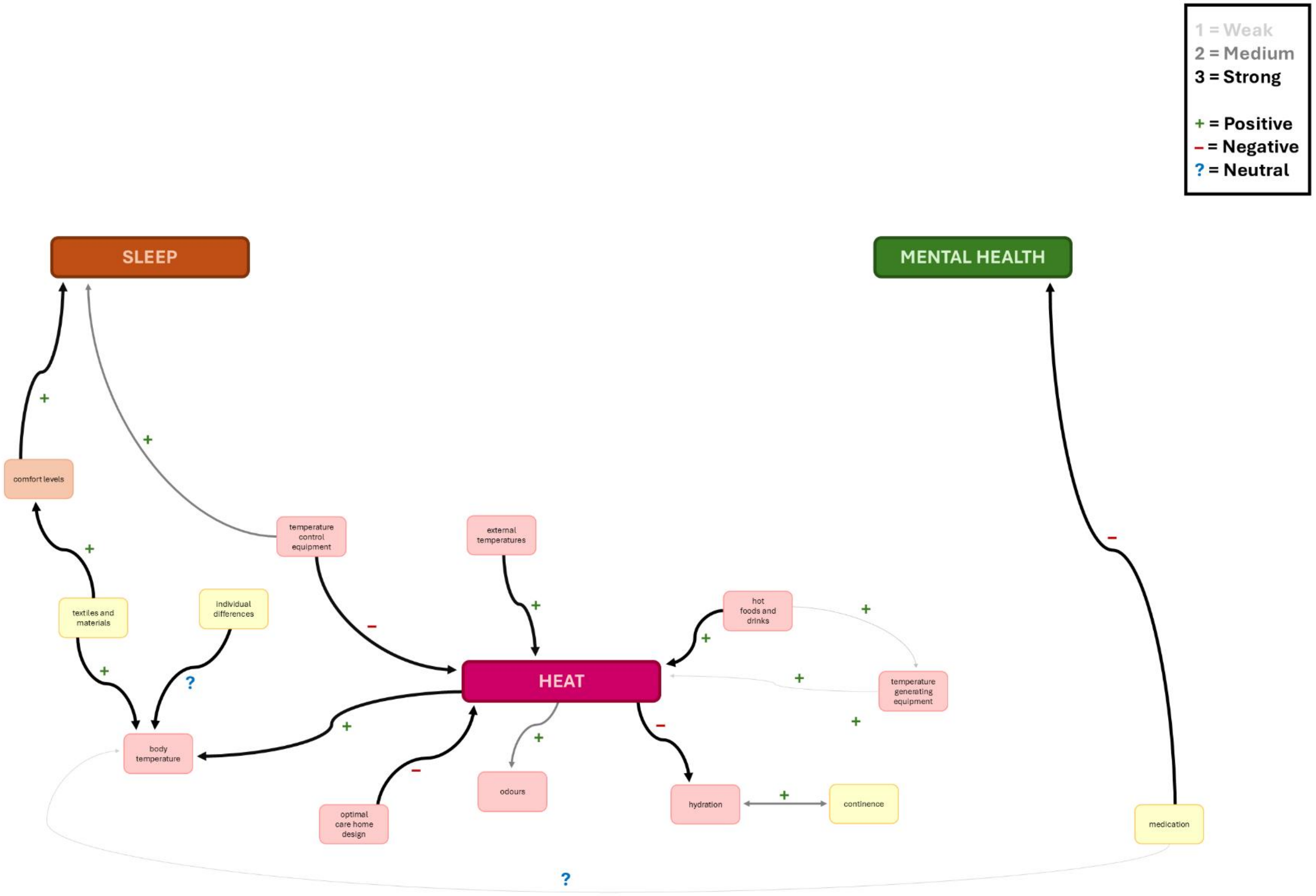

### Figure S2

*System map representing causal relationships of Sleep factors in Scottish Care Homes*

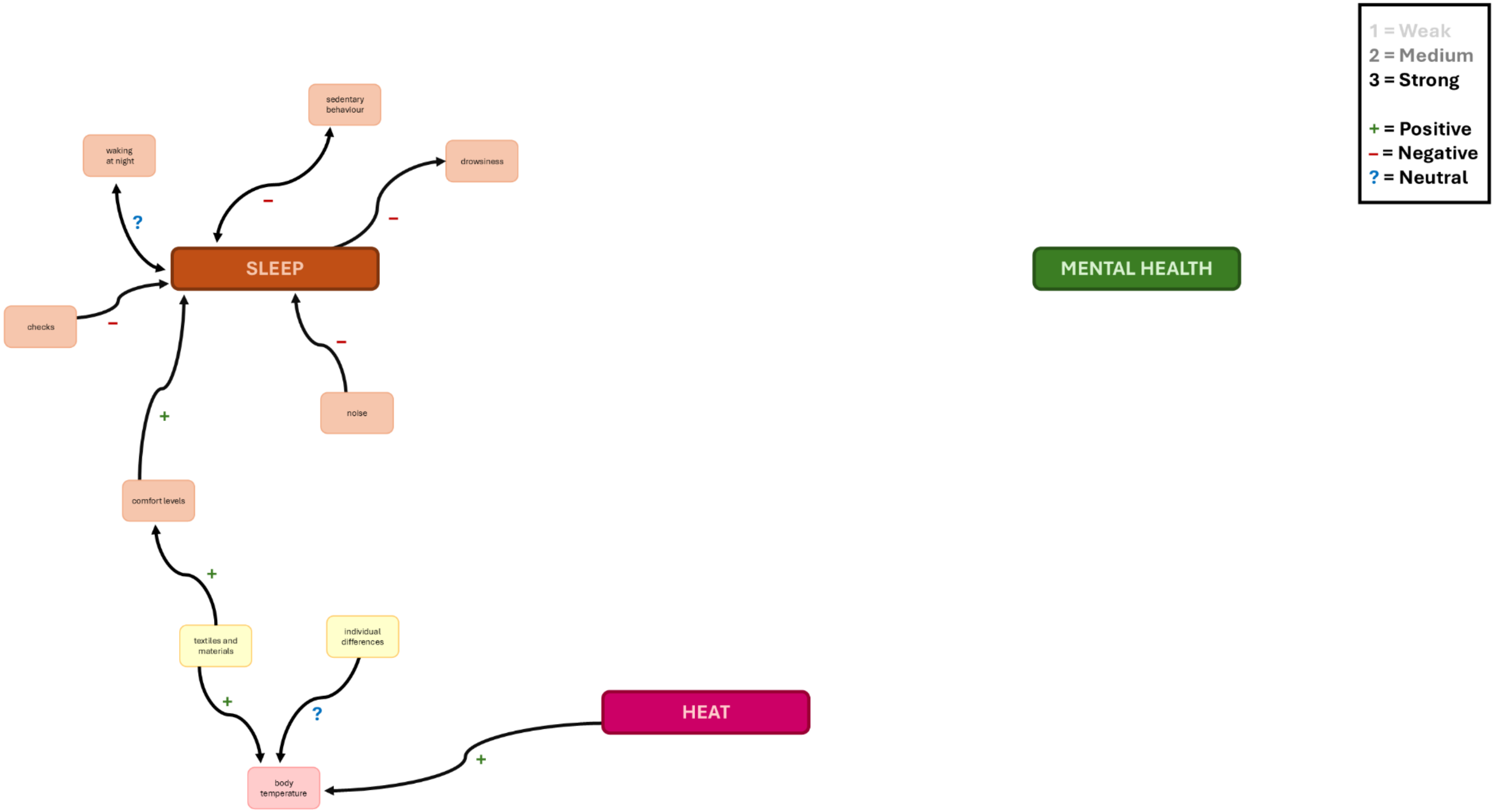

**Figure S3**

*System map representing causal relationships of Mental Health factors in Scottish Care Homes*

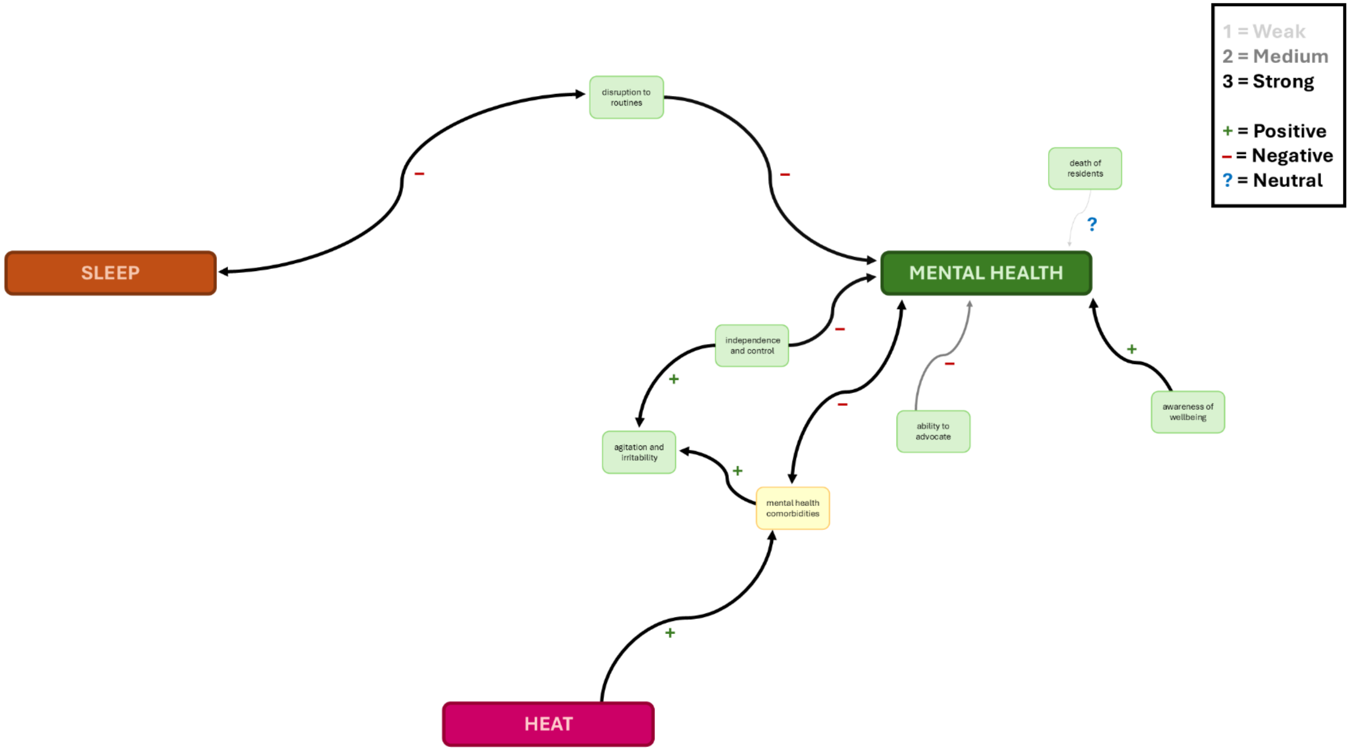

**Figure S4**

*System map representing causal relationships of General factors in Scottish Care Homes*

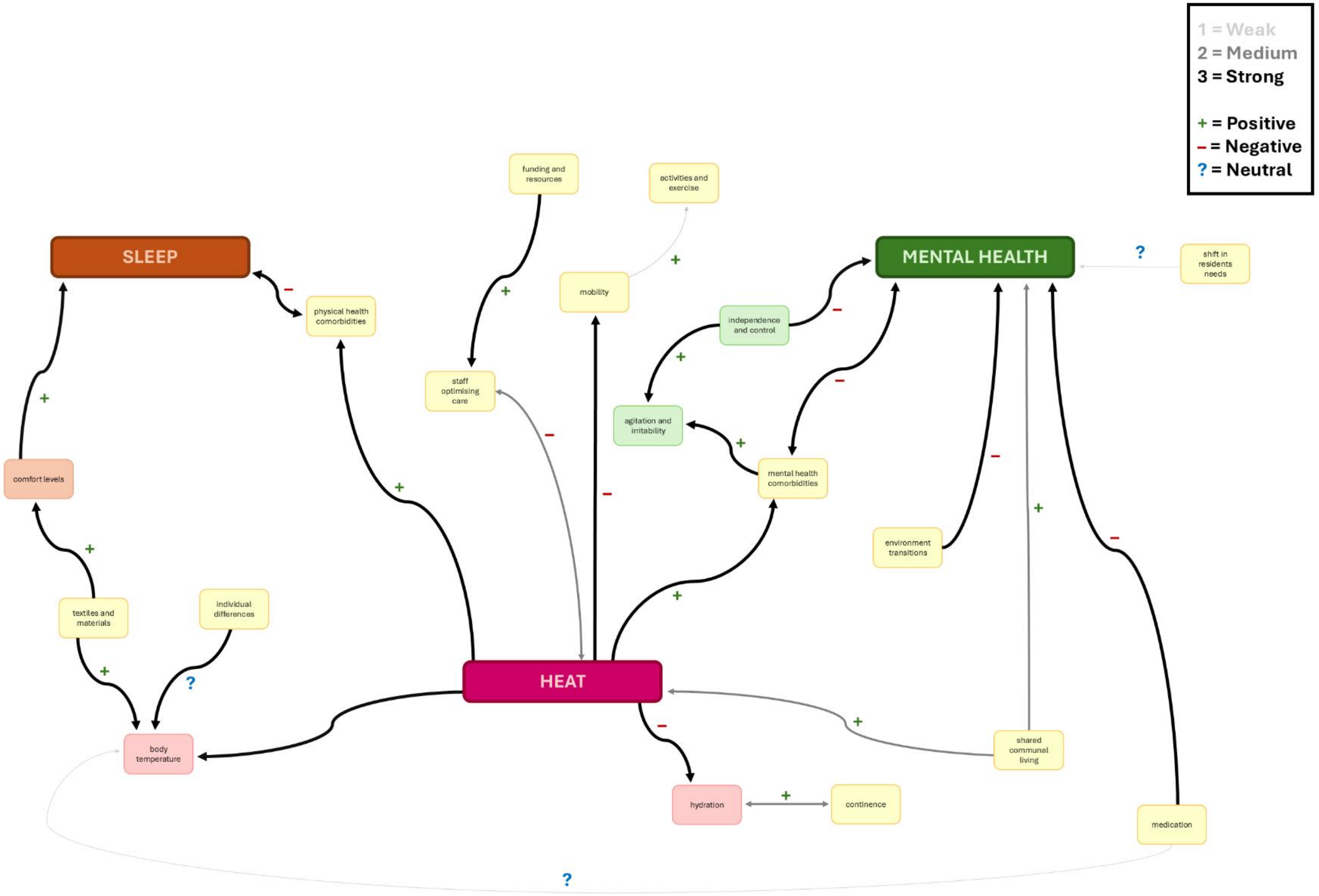

**Table S2**

*Key Balance*

| Description | Factor(s) | Quote |
| --- | --- | --- |
| Difficulty balancing personalisation and keeping temperature regulation under control | • *Independence and control*<br>• *Awareness of wellbeing*<br>• *Body temperature* | “I think that the main driver in trying to look at quality of life and mental health is for people having chances and being independent and you individualising everything. And actually, there's a lot of this mitigation against that, because actually you've got to keep them cool” (Florence, Local Authority Professional, W5) |
| Difficulty balancing hydration with continence considerations, especially at nighttime | • *Hydration*<br>• *Continence*<br>• *Waking at night* | “You don't want elderly people necessarily to drink too much before bed because then they'll have a disturbed sleep pattern when they get up urinating frequently” (Mhairi, Health Professional, W5) |
| Variability in preferred temperatures among residents and staff | • *Individual differences*<br>• *Shared communal living* | “So many people prefer different temperatures. [...] You have to just go by an average of, “let's just be warm”. But it's people's working environments as well” (Eleanor, Care Home Manager, W1) |

| | | |
|---|---|---|
| Retrofitting of air conditioning may lead to complaints due to differing temperature preferences | • *Temperature control equipment*<br>• *Individual differences*<br>• *Shared communal living* | “It was a grand old building that was not built for increased temperature at all. So, the owners of the care home brought in air conditioning to work in the shared areas during the day. Generally, it worked okay, but sometimes either they forgot to turn it on or people, different residents complained about it being too cold, so they would turn [it] off" (Peter, Family Care Home Resident, W1) |
| Residents typically like warm living environments, which can put strain on staff working in hot conditions | • *Staff optimising care*<br>• *Individual differences* | “Residents love the heat, so it's not like we can turn the heating off [...]. We still need to be on the floor and you can have a day where all the residents want the portable heating on. And if you're going into a room, [...] you're absolutely sweating” (Michael, Care Home Staff, W7) |
| Balancing the benefits of air conditioning retrofitting with the complications it presents | • *Optimal care home design*<br>• *Temperature control equipment*<br>• *Limited funding and resources*<br>• *Noise* | “All of the windows in care homes are those little safety wires so you can only open them to [a certain] amount, so you don't get a breeze. I don't know of a care home that has proper air conditioning, and they get hot, they get muggy, you've got a communal living space and staff, and residents with generally fairly high physical needs. It's hot. And fans just rotate around hot air. So you do need those proper air con units, which are expensive to run. But even with those, they are quite loud, so that could really impact somebody's wellbeing. Maybe they won't then be able to hear, they'll become withdrawn. All of this and |

| | | |
| --- | --- | --- |
| | | then to have one of them in every single person's room isn't feasible in terms of cost effectiveness, unless families were to buy them, which, they're already paying for care a lot of the time." (Eleanor, Care Home Manager, W1) |
| Residents prefer hot food and drinks, due to lifetime habits | • *Hot foods and drinks*<br>• *Disruption to routines* | “She always went for the more traditional dishes, the heavier dishes. And on every occasion, she would have a cup of tea, because that's what she always had. The thought of having orange juice or something cooler would never have occurred to her" (Peter, Family Care Home Resident, W1) |

**Table S3**

*Key Control Quotes*

| Description | Factor(s) | Quote |
| --- | --- | --- |
| There has been a perceived gradual increase in heat in care homes over the years, often indicated by odours | • *External temperatures*<br>• *Odours* | “Let's be honest, historically, it's not been a terribly warm climate. So yes, 1999 - 2000, it might be one day a year, “this is warm”. But over the years, there would be an increase in frequency of “Jesus, this is warm”. Or, a lot of the time, it would unfortunately be connected with really bad odours. […] So it's that very slight thing, but nobody's taking a note of it.” (Gordon, Local Authority Professional, W2) |

| | | |
|---|---|---|
| External temperature fluctuation from hot to cold weather is increasing, impacting residents' wellbeing | • *External temperatures* | “It's actually increasing, the issues with sleep and heat. I think because we're going through really cold weather to extreme heat, and we didn't really have that as much before - our seasons were more predictable" (Susan, Care Home Manager, W3) |
| Increased heat leads to dehydration, which then leads to confusion and irritability, particularly among residents who cannot communicate their discomfort, meaning the responsibility of monitoring overheating falls to staff | • *Hydration*<br>• *Agitation and irritability*<br>• *Ability to advocate* | "It causes dehydration, and that can cause confusion as well. I don't think their pain threshold is good when you've not had enough sleep. It can also make you quite short tempered and that's maybe not your normal presentation. You know, it makes people irritable. We all know what it's like if we're struggling to sleep, and sometimes we can do things, go and get a cold compress or whatever. The residents sometimes don't have that ability to make these decisions, so we are making decisions for them. They can't always tell you if they're uncomfortable. So, I think it [is] a major issue and I do think it's something we're all going to be dealing with in the next few years to a much higher level." (Susan, Care Home Manager, W3) |
| Residents who have poor sleep quality leads to a multitude of knock-on consequences for quality of life | • *Agitation and irritability*<br>• *Hydration*<br>• *Waking at night*<br>• *Drowsiness*<br>• *Mobility*<br>• *Medication*<br>• *Sedentary behaviour* | “Whenever you have someone who is having difficulty sleeping in a room, the first thing that will tell you they're having difficulty is their agitation levels will start to go up. Now, that agitation can be mild or that agitation can be really severe. Normally, whenever somebody is really badly agitated, then they're trying to get out of bed. They are slightly disorientated, you're afraid of them falling. And very often the solution to that is that you bring them along, put them in their comfortable chair, get their feet up, put on your blanket round about them, offer them drinks with something to eat, and keep an eye on them, to get them to have some sleep, because left alone and agitated, they won't sleep at all. But all of those things have a real awful effect, because someone who isn't sleeping well in the morning, they're going to be drowsy. If they're drowsy in the morning, then their nutritional intake is going to be affected for the whole of that day. If they're drowsy, they're not going to be mobilised in the way that they should. They're much more likely to be incontinent than they would have been before. They will probably be dehydrated because they won't have the energy [to drink]. As soon as you drop fluid, you start |

| | | |
| --- | --- | --- |
| | | to see the number of UTIs increasing among the population, chest infections. So it's a domino effect. There's a whole load of things that actually reduce the quality of their life and probably reduce the longevity of their life as well, because of what is actually happening. And very often, that's not recognised." (Beverley, Local Authority Professional, W4) |
| Increased heat leads to drowsiness and dehydration, which then impacts sleep quality, which then impacts mental wellbeing | • *Drowsiness*<br>• *Agitation and irritability*<br>• *Hydration*<br>• *Disruption to routines* | “If somebody's very hot, they're drowsy through the day because it's so hot, so then they don't waken properly, so they don't eat and drink properly, and then that can impact their whole physical wellbeing as well as their mental health because they'll be grouchy, they'll be tired because it's hot, so they're not drinking enough, they get dehydrated." (Eleanor, Care Home Staff, W1) |
| Limited control over temperatures, particularly for higher floors, can lead to depression among residents long-term | • *Temperature control equipment*<br>• *Optimal care home design*<br>• *Agitation and irritability* | “We can have control as in putting radiators up and down, but that's about it. And as the day goes on, heat rises. We've only got one unit open at the minute, so the first floor is horrendous. It's so warm, [and] a fan just moves the hot air around. You know, it can result in people actually becoming depressed because they don't know what to do. If you're not sleeping, everything seems 10 times worse if you're exhausted." (Susan, Care Home Manager, W3) |

**Table S4**

*Key Capacity Quotes*

| Description | Factor(s) | Quote |
| --- | --- | --- |
| The impact of external temperatures must be addressed immediately | • *External temperatures* | “The summers are getting hotter and hotter, it's not going to improve, and it's not going to change for the better. So I think we need to address that” (Jackie, Care Home Manager, W3). |
| Care home staff are extremely overstretched in their roles | • *Staff optimising care* | "So they're doing this job of two [staff members], going from medication to personal care, back to medication, to people work, and then they’ve not got time to get a good break. It's not in your job description, however, you couldn't walk past a resident who's incontinent and watch your colleagues suffering in heat, doing the job of other people, and just let a resident suffer. If you're busy, a resident will pick that up. So if they're struggling or having a bad day, they're not going to speak to you because they see you're busy. And especially older generation, they always think they're a burden. If you've not got staffing, you've not got that ability to ensure that residents are drinking enough water." (Michael, Care Home Staff, W7) |
| Staff struggle to optimise care during increased heat | • *Staff optimising care* | "When temperatures were very, very high, that didn't only have an impact on the resident, [but] it had an impact on staff working overnight, how they felt, because yes, we had complaints, we would go in and staff would be asleep, because it was warm, they were shattered. It also had an impact on the staff during the day. So yes, there is health and safety measures for a safe working environment. But, there are instances where yes, it's too warm for you, but if you go home and stop working, what are we going to do with 50 residents? And staff are aware of that and think, 'oh no, I'll carry on working', but it's too warm. It may be that staff won't be concentrating as much as |

| | | |
| --- | --- | --- |
| | | they should be. It would be interesting to find, is there an increase in missed medication when temperatures go up, because staff are not quite on the ball? What are accident rates when temperatures go up? What do staff notes look like when temperatures go up?” (Gordon, Local Authority Professional, W2) |
| Resources are scarce (both staff and equipment), and it falls on the privilege of the residents' family to bring in individual air conditioning units and help regulate temperatures | • *Temperature control equipment*<br>• *Funding and resources* | "I don't know how possible it would be to have control over heat in a care home setting. You can't turn the temperature down in a single room. The only thing is opening the window. I'm not sure how practical it would be if people had the option of having the heating turned on and off or up and down, something might be overlooked and somebody might be really vulnerable to cold. So I don't know how practical that is to have that. It's another job for [staff] to do. Resources are so scarce, obviously we would buy [a condensing unit], but within care homes, the funds and all that, I don't think it would be reasonable to expect them to provide that. We're happy to do it, but not everybody is in the position to do that. I think the heat is the one thing we can't do anything about, and we see how miserable it's made her" (Claire, Family Care Home Resident, W3) |
| Tackling this issue requires staff regularly documenting and reviewing residents' behaviours, and evaluating strategies to improve outcomes | • *Staff optimising care*<br>• *Funding and resources* | "It's about raising the general level of awareness of what heat can have an impact in people's sleep. So much goes back to staff having a good knowledge of the individual, staff having good record keeping, the home having a good record keeping system, somebody having the ability to review, and I don't mean that in a managerial sense, but an equal member of staff being able to sit down with records and say, “right, what is this person's sleeping pattern to begin with? Has heat had an impact on it? Has it changed it? And what is the outcome of that change being? How can I evidence that outcome?” You need somebody on the ground saying “This is working. Here's what's working. This is why it's working. This is the improvement that we are making to people's lives” (Gordon, Local Authority Professional, W2) |

| | | |
|---|---|---|
| Solutions involve care homes independently thinking for themselves (which is more likely to be prevalent in richer care homes) | • *Staff optimising care*<br>• *Funding and resources* | "Yes, the care homes do give out ice cream and ice lollies. But what percentage would automatically think of doing that? Chances are they would be the care homes that are already highly regarded and well thought of. Then you drop down a level and you might get one or two that are thinking about doing the ice creams on Friday. But then you get to the slightly poorer tier homes and that just would not be in [their budget]. Can I charge the resident for their ice cream? So it's about changing the culture within the care home so that people automatically think, “no, this is what we're going to do” (Gordon, Local Authority Professional, W2) |
| Authorities are unwilling to implement or fund solutions to tackle this issue in care homes | • *Funding and resources* | "Knowledge and solutions and probably just as important as investment and funding is a thing that I look at and I, you know, I don't envy you your job, because this problem is not going to go away. We know that. But I see lots of people with good ideas, but they're not willing to implement or fund or whatever. And I think that's a really difficult problem that you guys have got to overcome" (Peter, Family Care Home Resident, W1) |
